# “What do you feel most impacts your Quality of Life?”. A content analysis of responses to the EUonQoL-Kit open-ended question by sociodemographic and clinical characteristics of people living with and beyond cancer

**DOI:** 10.64898/2026.12.10.26370128

**Authors:** Sara Iadecola, Merel Engelaar, Inke Minnée-van Braak, Michela Monfredini, Liliana Saia, Marcello Lo Verde, Ileana Facetti, Carina Dantas, Caitriona Higgins, Tapani Kalmi, Laura Pinnavaia, Femke van Schelven, Nanne Bos, Iris van der Heide, Mogens Groenvold, Montse Ferrer, Olatz Garin, Hugo Vachon, Augusto Tommaso Caraceni, Luana Caselli, Rosalba Miceli, Federico Borgogni, Chiara Marzorati, Gabriella Pravettoni, Marianne Guren, Galina Velikova, Alexandra Gilbert, Gennaro Ciliberto, Daniela Doege, Nataša Aničić, Maria José Bento, Ana Carneiro, Michal Chovanec, Philip Debruyne, Nicole Erikson, Orsolya Horvath, Angelos Kassianos, Tomas Kazda, Ekaterina Kldiashvili, Iwona Lugowska, Johanna Mattson, Helidon Nina, Liina Pääbo, Andrea Pace, Ivica Ratosa, Marie Robert, Gerald Sendlhofer, Antonio Tanzilli, Vahur Valvere, Cinzia Brunelli, Sara Alfieri, the EUonQoL Working Group

**Author notes:** **Corresponding author** Cinzia Brunelli.

## Abstract

**Background:** Standardised quality of life (QoL) questionnaires rely primarily on predefined items that may not fully capture what matters most to people living with and beyond cancer. This study explored the aspects identified as most impactful on QoL through responses to an open-ended question included in the European Oncology Quality of Life toolkit (EUonQoL-Kit), developed within the EUonQoL project, and examined differences across sociodemographic and clinical characteristics.

**Patients and methods:** Data were collected in a multicentre, cross-sectional study across 44 clinical sites in 25 EU Member States and 7 associated countries. Adults with a current or previous cancer diagnosis completed the EUonQoL-Kit in 27 languages. Responses were coded using a framework co-developed by researchers and people with lived experience of cancer, comprising five specific domains and a sixth overarching domain emerging from textual analysis. Associations between each subdomain and participant characteristics were assessed using Pearson’s chi-square tests with Benjamini–Hochberg false discovery rate correction.

**Results:** Among 4,284 participants (median age 64.3 years; 52.2% female), 3,350 (78.2%) answered the open-ended question. The most frequently reported aspects were physical symptoms (19.8%), overall health (13.0%), relationships and connectivity (11.8%), emotions and feelings (10.8%), and impact of the care pathway (10.2%). Participants needing palliative care more frequently identified physical symptoms, mobility limitations, and loss of independence, whereas survivors more often mentioned relationships and connectivity, self-efficacy, and spirituality. Younger participants more frequently reported work, body image, relationships, and self-efficacy; women more often expressed emotional, relational, body-image, and communication concerns. Patterns also varied by European region, education, and disability status.

**Conclusions:** The open-ended question captured QoL aspects beyond physical symptoms and highlighted variations in patients’ priorities across groups. Complementing standardised QoL assessments with open-ended responses may provide a more comprehensive understanding of these priorities, supporting more inclusive assessment tools and informing healthcare policy. ClinicalTrials.gov registration: NCT05947903.

## Introduction

Quality of life (QoL) is a broad, multidimensional concept defined by the World Health Organization (WHO) as an individual’s perception of their position in life within the context of their culture and value systems, and in relation to their goals, expectations, standards, and concerns. It encompasses physical health, psychological well-being, level of independence, social relationships, personal beliefs, and interactions with the surrounding environment ^1,2^.

QoL is commonly evaluated using patient-reported outcome measures (PROMs), which are standardised questionnaires intended to provide a direct, patient-centred perspective on the lived experience of disease and treatment ^3^, complementing traditional clinical indicators that may fail to capture subjective aspects of health ^4^. PROMs are commonly used to evaluate treatment efficacy, toxicity, and overall QoL across the cancer care continuum, from disease diagnosis to active treatment, survivorship and palliative care ^5^.

Closely related, patient-reported experience measures (PREMs) focus on patients’ perceptions and experiences of healthcare delivery rather than health status itself ^6^. While PROMs assess “what” patients experience in terms of symptoms and functioning, PREMs assess “how” care is delivered, including aspects such as communication with healthcare professionals, coordination of care, and satisfaction with services ^7^. Together, PROMs and PREMs represent complementary dimensions of patient-centred evaluation. Their integration enables a more comprehensive assessment of healthcare quality, encompassing both effectiveness and patient experience ^7–9^.

Assessing health and healthcare experience directly from the patient perspective, including symptom burden, physical and emotional functioning, overall QoL, and experiences of care, complements traditional population-level metrics such as cancer incidence and survival. When collected systematically and using standardised instruments like the European Oncology Quality of Life toolkit (EUonQoL-Kit) ^10^, such data can provide comparable population-level data to identify differences in outcomes and experiences across populations and settings, monitor inequalities, and support the planning and evaluation of healthcare policies and interventions.

While standardised PROMs and PREMs are essential for ensuring consistent and comparable measurement across populations and settings, their fixed set of items constrains the assessment to predefined aspects of health and healthcare experience, potentially limiting their ability to capture the full range of issues everything that matters to patients. Incorporating open-ended questions can complement this standardised approach by allowing individuals to express QoL concerns in their own words. This is especially valuable in large and heterogeneous populations, where individuals’ perceptions and experiences may differ across sociodemographic, clinical, and geographical contexts. Within the framework of the EUonQoL project, the present work aimed to identify the aspects perceived by participants as having the greatest impact on their QoL, through responses to an open-ended question included in the EUonQoL-Kit, and to investigate whether these aspects vary by sociodemographic and clinical characteristics.

## Materials and methods

### Study design and target populations

The present analysis is based on data collected through the multicentre, observational, cross-sectional study of the EUonQoL project ^11^ funded by the European Union under the Cancer Mission. The study, conducted between 22 August 2024 and 7 July 2025, involved more than 4,200 cancer patients and survivors across 44 clinical sites in 25 European Union Member States and 7 associated countries (ClinicalTrials.gov, NCT05947903, 2023–06-28).

Eligible participants were adults (≥18 years) with a current or previous cancer diagnosis and belonging to one of three target populations: patients undergoing tumour-directed treatment; cancer survivors, and patients needing palliative care. Additional eligibility criteria are described in the study protocol ^10^.

### The EUonQoL-Kit and its conceptual framework

The EUonQoL-Kit is a set of self-reported questionnaires (a toolkit) developed within the EUonQoL project to assess QoL across the cancer continuum and support international and national QoL research to address cancer care policy-making through the collection of comparable population-level information. The toolkit was developed through a mixed-method co-creation process involving patients and other stakeholders across Europe ^12–17^.

The EUonQoL-Kit is based on a conceptual framework that comprises five QoL domains: physical health, psychological wellbeing, social health, overall health, and healthcare experience, each encompassing several subdomains. A sixth overarching QoL domain emerged inductively from the qualitative content analysis of responses to the questionnaire’s final open-ended question ^18^ and includes the environmental subdomain. The framework development process and its detailed description are reported elsewhere ^16,19^.

### Questionnaire administration and open-ended question

The EUonQoL-Kit was administered electronically in 27 languages spoken across the countries where data collection took place. Participants completed the version corresponding to their target population, comprising a predefined set of population-specific closed-ended items assessing multiple dimensions of QoL and patient-reported experience. All versions also included the Write in Three Symptoms/Problems (WISP) question ^20^ and a final open-ended question “Having completed the questionnaire, what do you feel most impacts your quality of life?”, which invited participants to freely describe the aspects they perceived as having the greatest impact on their overall QoL. The present study focuses on the analysis of responses to the final open-ended question.

### Co-researchers’ contribution

Five individuals with lived experience of cancer, either as patients or family caregivers, have been actively involved throughout the EUonQoL project as co-researchers, collaborating with the research in several activities ^21^. In the context of the present work, the five co-researchers contributed to the development of the framework for the analysis of the open-ended question responses, working alongside nine researchers. They were also involved in selecting the sociodemographic and clinical characteristics to be investigated in relation to the coded open-ended question responses, interpreting the findings, and contributing to decisions on how best to present the results visually.

### Data analyses

Responses to the final open-ended question were translated into English by professional translators and subsequently coded using the EUonQoL framework (**Supplementary Table S1**). The English translations were divided between two teams working in pairs, with coding focusing on the topics mentioned, irrespective of their valence (positive, negative or neutral). The initial coding was double-checked, and any uncertainties or discrepancies were discussed between team leaders to reach consensus. The detailed qualitative analysis of the textual responses including domains and subdomains of the coding system has been reported elsewhere ^19^.

For the present analysis, the assigned codes were converted into binary variables indicating whether each subdomain was mentioned (1) or not mentioned (0) for each participant. Participants who did not respond to the open-ended question were not assigned any code, whereas responses indicating that nothing affected their QoL were assigned the code “Nothing”, and responses that could not be understood were assigned the code “Incomprehensible”. In all latter three cases, a value of 0 was assigned across all subdomains.

Participant sociodemographic and clinical characteristics, overall and across the three target populations, were summarised using frequencies (n) and percentages (%) for categorical variables and quantiles for numeric variables.

Frequencies (n) and percentages (%) of participants mentioning each domain and subdomain were calculated using the full study cohort as the denominator. As participants could mention multiple domains and subdomains, the corresponding percentages could sum to more than 100%. Bivariate analyses examined associations between the mention of each subdomain and sociodemographic and clinical characteristics, including target population (patients in active treatment, survivors, patients in need of palliative care), European region of data collection (with countries grouped according to the EuroVoc geographical classification ^22^), sex, age group, educational level, financial situation, disability status, living arrangement and area of residence. Associations were assessed using Pearson’s chi-square test. To account for multiple testing, p-values (p) were adjusted using the Benjamini–Hochberg false discovery rate (FDR) procedure ^23^, with statistical significance defined as an adjusted q-value < 0.01 (q).

All statistical analyses were performed using R (version 4.5.1; R Foundation for Statistical Computing, Vienna, Austria).

### Ethical considerations

The study was conducted in accordance with the principles of the Declaration of Helsinki and the ethical principles of observational research involving potentially vulnerable patients. The study was approved by the Ethics Committee of the coordinating centre (Fondazione IRCCS Istituto Nazionale dei Tumori di Milano), Comitato Etico Territoriale Lombardia 4 (approval number INT 106/23). All participating clinical centres received ethical approval from their respective local Ethics Committees. Written informed consent was obtained from all participants.

## Results

A total of 4,302 participants were enrolled across 44 European cancer centres, of whom 4,284 started completing the EUonQoL-Kit and were therefore included in the analysable sample (1,747 in active treatment, 1,255 survivors, and 1,282 in need of palliative care). The median age was 64.3 years (Q1–Q3: 53.6–72.3), and 52.2% were female. Participants were recruited across four European regions, with the largest proportion from Eastern Europe (33.0%). Overall, 73.4% had completed at least upper secondary education, 16.8% reported spending more than their income, and 27.4% reported having a disability. Full participants’ sociodemographic and clinical characteristics are detailed in **Supplementary Table S2**.

Of the 4,284 participants who started completing the EUonQoL-Kit, 3,350 (78.2%) provided a response to the open-ended question. **Figure 1** shows the frequencies (n) and percentages (%) of aspects mentioned by participants as impacting their QoL and mapped onto QoL subdomains of the EUonQoL framework, ordered by frequency within each domain. At the domain level, physical health was mentioned by 32.4% (1,390/4,284) of participants, followed by psychological wellbeing (1,126/4,284, 26.3%), social health (1,066/4,284, 24.9%), overall health (684/4,284, 16.0%), and healthcare experience (580/4,284, 13.5%).

**Figure 1.**
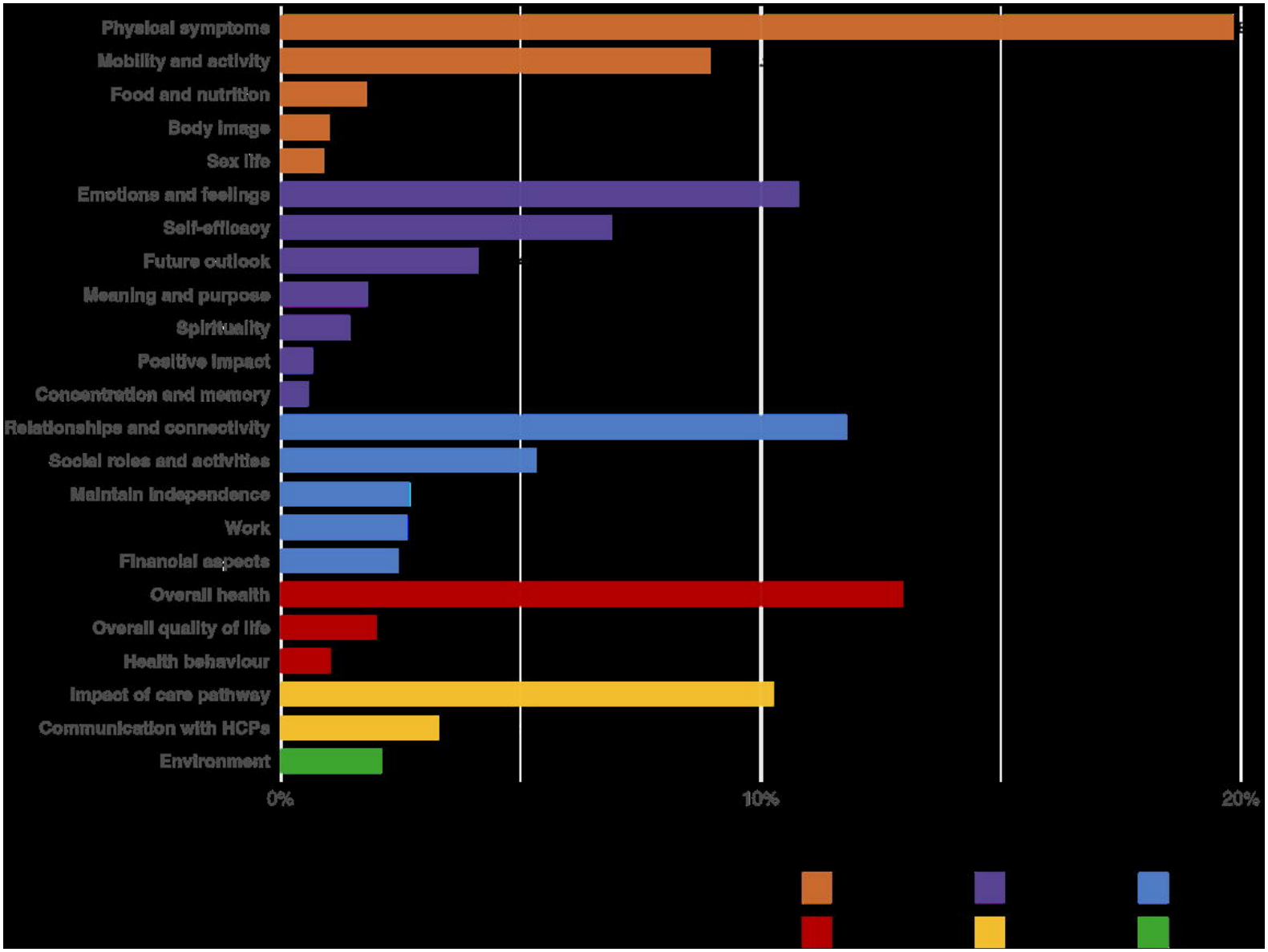
Distribution of aspects identified as most impactful on quality of life across EUonQoL domains and subdomains. Horizontal bars represent the number (n) and percentage (%) of participants reporting each quality of life subdomain. Subdomains are grouped by the six EUonQoL domains and colour-coded as follows: physical health (orange), psychological wellbeing (purple), social health (blue), overall health (red), healthcare experience (yellow), and overarching (green).

At the subdomain level, physical symptoms was the most frequently reported among the 4,284 participants (850/4,284, 19.8%), followed by overall health (555/4,284, 13.0%), relationships and connectivity (505/4,284, 11.8%), emotions and feelings (462/4,284, 10.8%), and impact of the care pathway (439/4,284, 10.2%). All remaining subdomains were reported by fewer than 10% of participants. Within the physical health domain, mobility and activity (383/4,284, 8.9%) was the second most frequently reported subdomain, whereas the remaining physical health subdomains were each mentioned by fewer than 2% of participants. In the psychological wellbeing domain, self-efficacy (295/4,284, 6.9%) and future outlook (176/4,284, 4.1%) followed emotions and feelings, while social roles and activities (228/4,284, 5.3%) ranked second within the social health domain. In the overall health and healthcare experience domains, overall quality of life (85/4,284, 2.0%) and communication with healthcare professionals (141/4,284, 3.3%) were reported considerably less frequently than overall health and impact of the care pathway, respectively. The new environment subdomain, identified through qualitative content analysis, was reported by 2.1% (90/4,284) of participants.

Heatmaps illustrating the frequency of QoL subdomain mentions across participant characteristics are shown in **Figures 2-5** and **Supplementary Figures S1-S3**, with asterisks next to subdomain labels indicating statistically significant associations, whereas variables for which no associations were identified are presented in **Supplementary Figures S4-S5**. Pearson’s chi-squared tests with FDR correction identified significant associations between several QoL subdomains and target population, European region, age group, sex, educational level, financial situation, and disability status.

**Figure 2.**
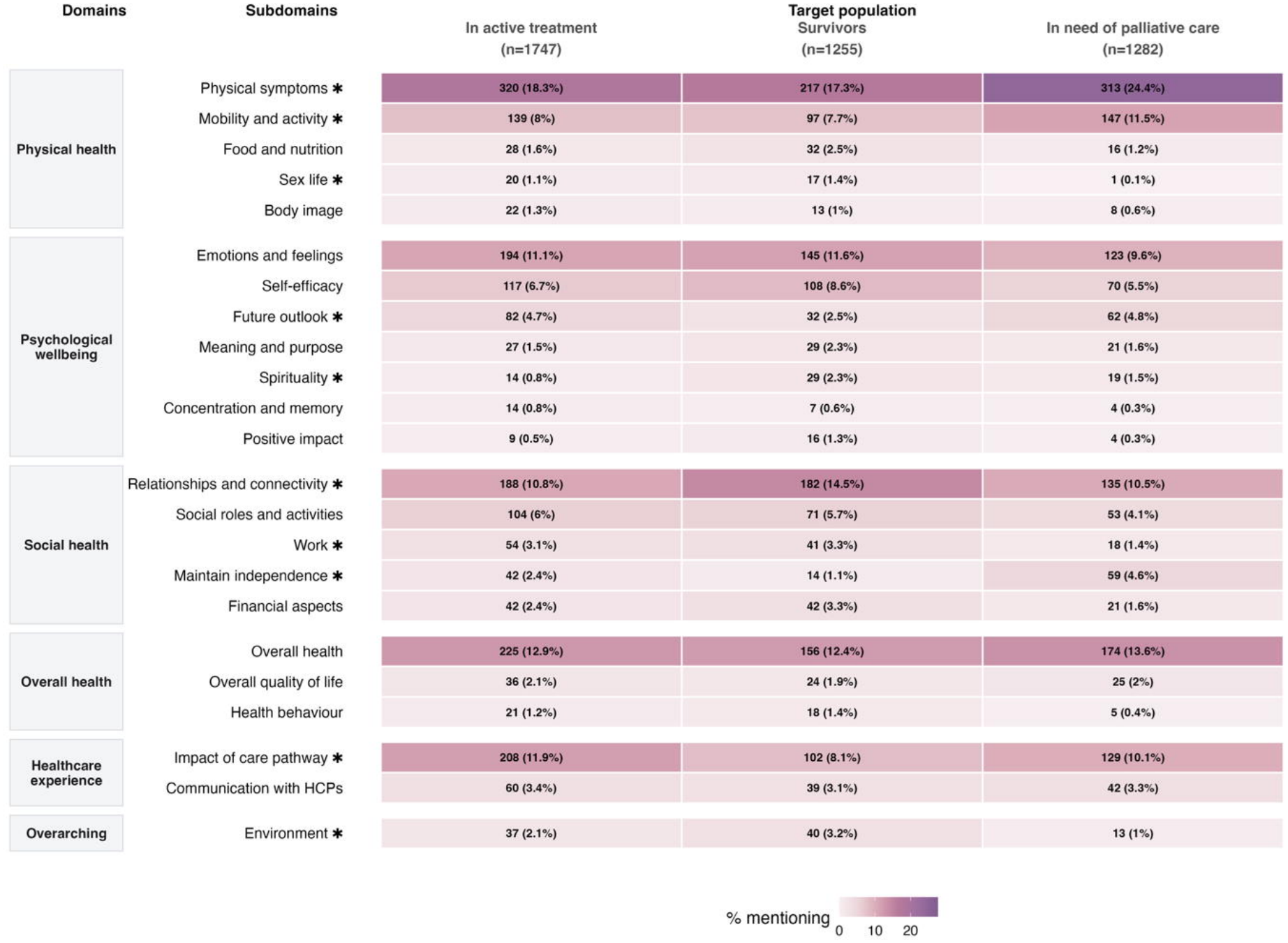
Quality of life aspects across EUonQoL subdomains by target population. Heatmap showing the frequency of mentions for each quality of life subdomain among participants in active treatment (n = 1,747), cancer survivors (n = 1,255), and individuals in need of palliative care (n = 1,282). Values in each cell indicate the number (n) and percentage (%) of participants mentioning the corresponding subdomain, while colour intensity reflects the percentage of participants reporting that aspect. Subdomain labels with asterisks indicate a statistically significant association between the subdomain and target population after False Discovery Rate correction (q < 0.01).

Distinct patterns emerged across participant target populations. Compared with patients in active treatment and survivors, patients needing palliative care more frequently mentioned physical symptoms, mobility and activity, and maintaining independence. Survivors more frequently mentioned relationships and connectivity, spirituality, and environmental aspects, while work and sex life were more frequently mentioned by patients in active treatment and survivors than by those needing palliative care. Future outlook was more frequently mentioned by patients in active treatment and those needing palliative care than by survivors, whereas the impact of the care pathway was most frequently mentioned by patients in active treatment (**Figure 2**).

Across European regions, physical symptoms and future outlook were most frequently mentioned in Western Europe, mobility and activity and emotions and feelings in Southern Europe, and relationships and connectivity, financial aspects, overall health, and environmental aspects in Eastern Europe. Maintaining independence was most frequently mentioned in Southern Europe, while the impact of the care pathway was most frequently mentioned in Western Europe (**Figure 3**).

**Figure 3.**
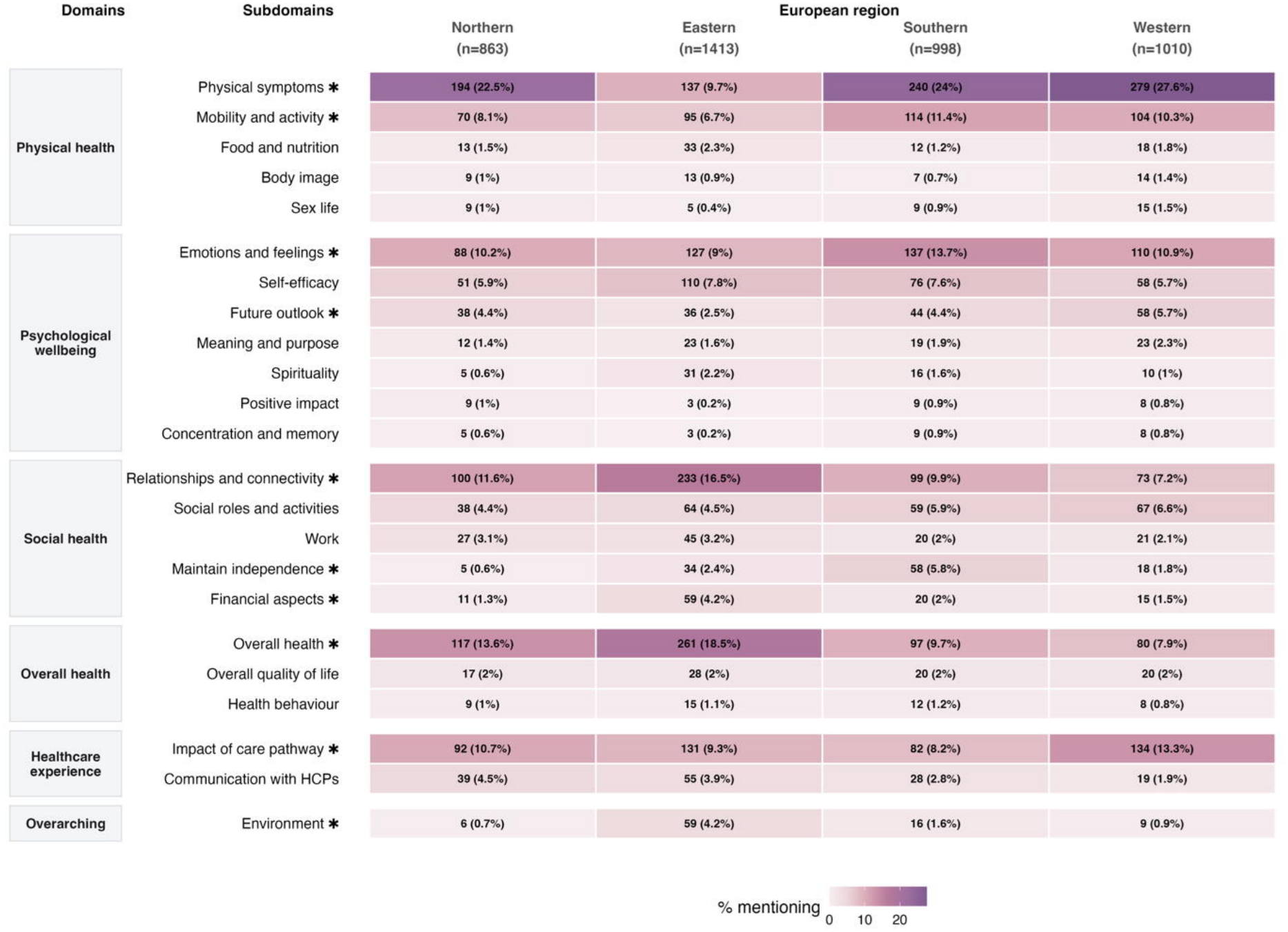
Quality of life aspects across EUonQoL subdomains by European region. Heatmap showing the frequency of mentions for each quality of life subdomain among participants from Northern (n = 863), Eastern (n = 1,413), Southern (n = 998), and Western Europe (n = 1,010). Values in each cell indicate the number (n) and percentage (%) of participants mentioning the corresponding subdomain, while colour intensity reflects the percentage of participants reporting that aspect. Subdomain labels with asterisks indicate a statistically significant association between the subdomain and European region after False Discovery Rate correction (q < 0.01).

Younger participants more frequently mentioned body image, emotions and feelings, self-efficacy, relationships and connectivity, work, and health behaviour, with generally decreasing frequencies across older age groups (**Figure 4**). Women more frequently mentioned body image, emotions and feelings, and self-efficacy, whereas men more frequently mentioned sex life (**Figure 5**).

**Figure 4.**
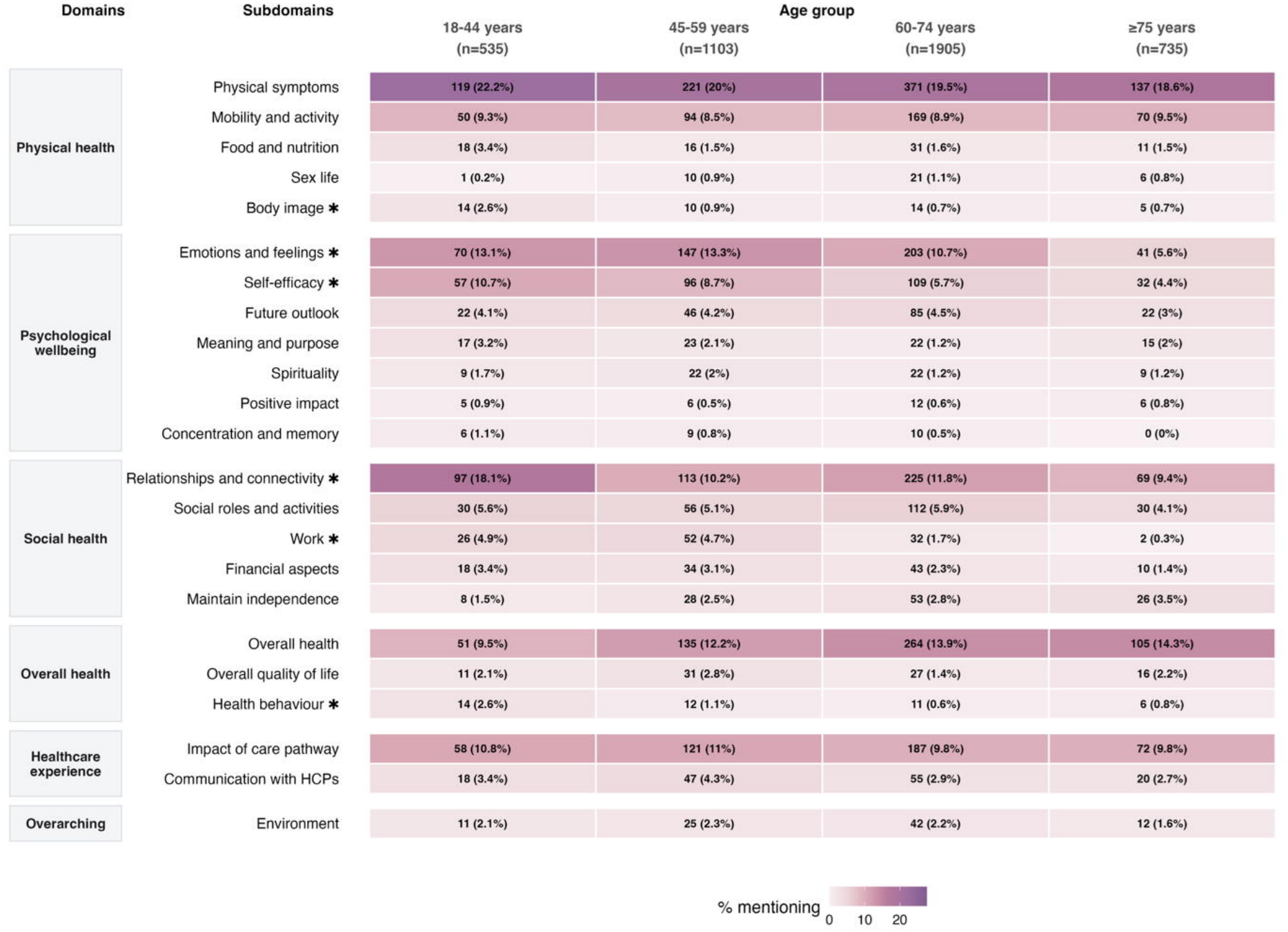
Quality of life aspects across EUonQoL subdomains by age group. Heatmap showing the frequency of mentions for each quality of life subdomain among participants aged 18-44 years (n = 535), 45-59 years (n = 1,103), 60-74 years (n = 1,905), and ≥75 years (n = 735). Values in each cell indicate the number (n) and percentage (%) of participants mentioning the corresponding subdomain, while colour intensity reflects the percentage of participants reporting that aspect. Subdomain labels with asterisks indicate a statistically significant association between the subdomain and age group after False Discovery Rate correction (q < 0.01).

**Figure 5.**
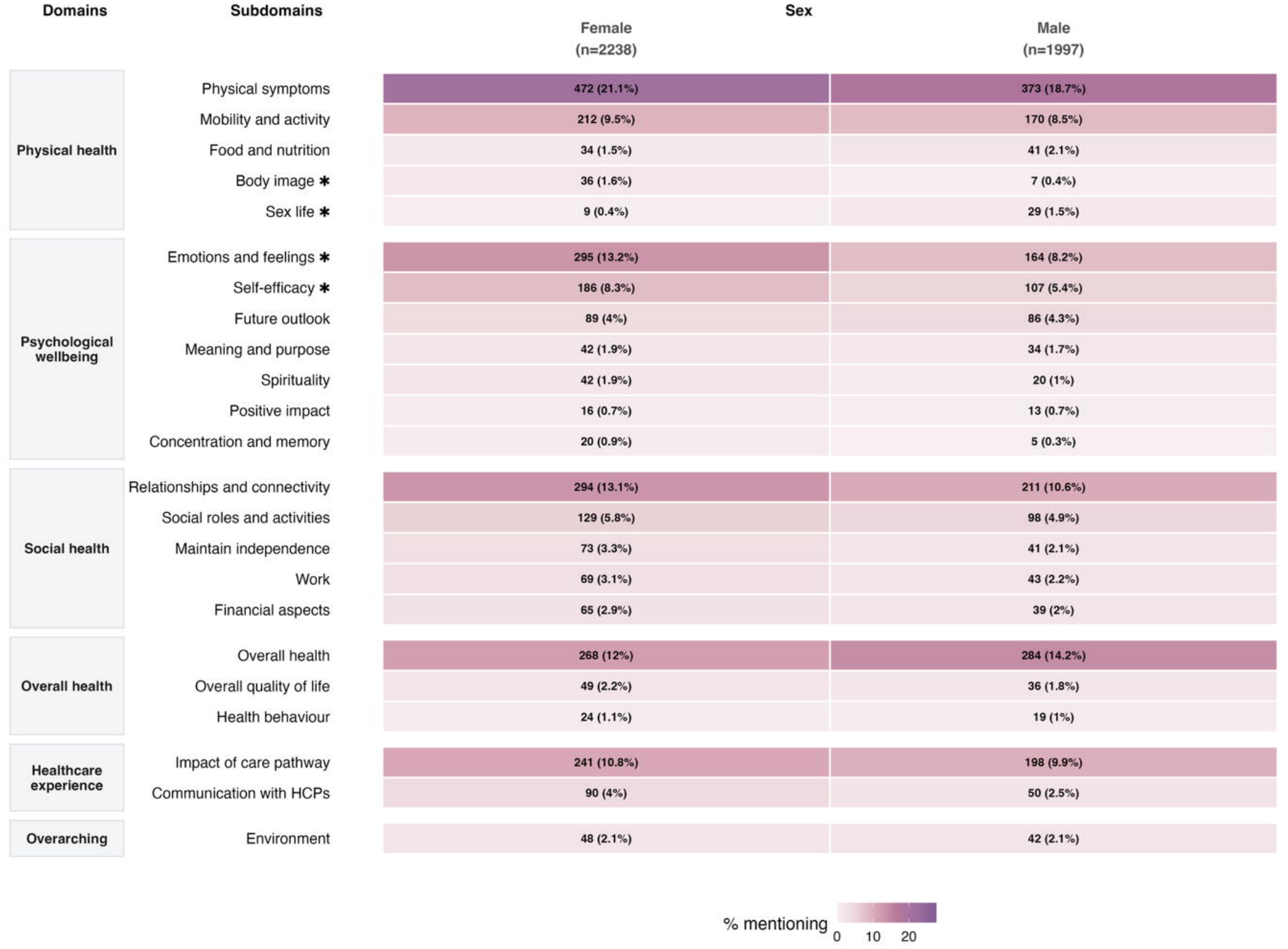
Quality of life aspects across EUonQoL subdomains by sex. Heatmap showing the frequency of mentions for each quality of life subdomain among female (n = 2,238) and male (n = 1,997) participants. Values in each cell indicate the number (n) and percentage (%) of participants mentioning the corresponding subdomain, while colour intensity reflects the percentage of participants reporting that aspect. Subdomain labels with asterisks indicate a statistically significant association between the subdomain and sex after False Discovery Rate correction (q < 0.01).

Participants with higher educational attainment more frequently mentioned emotions and feelings and the impact of the care pathway (**Supplementary Figure S1**). Financial aspects were most frequently mentioned by participants spending more than their income (**Supplementary Figure S2**), while participants with disabilities more frequently mentioned physical symptoms, mobility and activity, and maintaining independence than those without disabilities (**Supplementary Figure S3**).

No significant associations were observed for living arrangement (**Supplementary Figure S4**) and area of residence (**Supplementary Figure S5**).

## Discussion

PROMs provide standardised measures of predefined aspects of health and functioning, yet they may not fully capture patients’ experiences in their daily lives. Incorporating an open-ended question into the EUonQoL-Kit enabled the identification of individual priorities that might otherwise be overlooked by its closed-ended items. In QoL questionnaires used in oncology settings, open-ended questions often yield low response rates due to the cognitive and emotional effort they require ^24,25^. In this study, however, the high response rate to the open-ended question (78.2%) suggests substantial participant engagement and willingness to describe their QoL in their own words. This finding suggests that participants may have perceived the open-ended question as a valuable opportunity to express what matters most to them rather than merely as an additional burden, supporting its inclusion as a complementary component of QoL assessment.

The content of the responses revealed a broad range of QoL aspects perceived by participants as most impactful. In line with previous studies analysing similar open-ended responses ^24,26^, the domain with the highest response rate was physical health, followed by psychological well-being, social health, overall health, healthcare experience, and, finally, the overarching QoL domain. When examining the response rates by subdomain, physical symptoms emerged as the single most frequently reported aspect (19.8%), highlighting the continued relevance of symptom control of patient-centred cancer care regardless of disease stage ^27^. However, the most frequently reported subdomains other than physical symptoms were relationships and connectivity (11.8%), emotions and feelings (10.8%), and the impact of the care pathway (10.2%). This result suggests that patients perceive QoL as a multidimensional concept, highlighting the relevance of psychological, social and healthcare-related aspects alongside physical health ^12,15^.

Subdomain reporting patterns vary substantially across target populations, suggesting that the salience of QoL concerns may differ across phases of the cancer continuum. Patients needing palliative care more than others groups frequently reported physical symptoms, and maintaining independence, reflecting the progressive functional decline and high symptom burden typical of advanced disease ^28^. In contrast, cancer survivors more frequently emphasised relationships and connectivity, self-efficacy, and spirituality. This shift from managing physical limitations to psychosocial reintegration underscores the distinct challenges of survivorship, where restoring agency, managing long-term identity changes, and maintaining interpersonal networks become paramount once active treatment ceases ^29^. Compared to survivors and patients needing palliative care, those in active treatment reported the highest burden regarding the impact of the care pathway, reflecting the immediate practical and logistical demands of ongoing therapies. Moreover, they exhibited a heightened concern for future outlook compared to survivors, likely driven by prognostic uncertainty during treatment, while placing notably less emphasis on spirituality. Overall, these data seem to corroborate the importance of considering the distinct needs and priorities of various populations, consistent with existing literature in this field ^30,31^.

A comparative analysis across European regions reveals notable differences in the distribution of domains and subdomains reported by participants. In Western, Southern, and Northern Europe, physical symptoms clearly represent the most frequently mentioned concern, whereas they are substantially less predominant in Eastern Europe. Conversely, Eastern Europe exhibits a greater emphasis on overall health perception and relationships and connectivity, alongside a higher frequency of financial aspects and environmental factors. These patterns align with existing European evidence documenting substantial geographic disparities in cancer care and QoL across Europe ^32^. Specifically, the higher prominence of financial and environmental concerns in Eastern Europe mirrors well-documented socioeconomic gradients, lower per-capita oncology expenditure, and slower access to therapies compared to Western countries, while also reflecting cross-cultural differences in how general health status is weighted relative to specific symptom burden ^33^. Furthermore, Southern Europe is characterised by a more pronounced focus on emotions and feelings, and maintaining independence, likely reflecting cultural norms centered on family networks and functional autonomy. Finally, Western Europe demonstrates the highest proportions regarding the impact of the care pathway and future outlook, which may be driven by the high intensity and organizational complexity of structured clinical protocols and active treatments in these healthcare system ^34,35^.

Analysis by age group highlights how QoL priorities vary across life stages. Among younger and middle-aged adults, psychosocial and relational dimensions carry substantially greater burden. Specifically, young adults place markedly stronger emphasis on relationships and connectivity, self-efficacy, body image, and health behaviors. These findings reflect the profound disruption caused by a cancer diagnosis during a life phase centered on identity formation, social and romantic relationships, and active control over one’s future ^36^. Similarly, work-related concerns are concentrated almost exclusively within the active working-age groups, while emotional distress peaks among young and middle-aged adults before declining steadily with advancing age. Conversely, as age increases, attention shifts progressively from discrete psychosocial or occupational domains toward a more global and functional perspective of health: overall health perception rises steadily across older cohorts, accompanied by a gradual increase in the importance attributed to maintaining independence. This suggests that for older patients, who are largely retired and more likely to manage concurrent comorbidities, preserving good overall health and daily autonomy becomes the primary priority, alongside lower reported emotional reactivity^37^.

Analysis by sex demonstrates statistically significant differences across specific subdomains of physical health and psychological wellbeing. In line with large-scale European registry data showing greater reported emotional burden among women with cancer ^38^, female participants more frequently report concerns related to emotions and feelings, self-efficacy, and body image. This pattern reflects both a greater female propensity to verbalize and process the psychological impact of illness, as well as the heightened identity-related distress associated with visible treatment-induced physical alterations, such as chemotherapy-induced alopecia or surgical outcomes in breast cancer ^39–41^. Conversely, men mention sex life significantly more often than women, a finding largely attributable to the frequent functional sequelae of treatments for male-specific malignancies, particularly prostate cancer, and the central role that sexual functioning and masculinity play in men’s perception of health-related quality of life ^42^.

Analysis by educational level shows that statistically significant differences emerge for emotions and feelings as well as impact of the care pathway, both increasing progressively with higher educational attainment toward the post-secondary group. A similar upward gradient is also observed across several other subdomains, including relationships and connectivity, self-efficacy, communication with healthcare professionals, and future outlook. These findings suggest that higher education is associated with greater awareness, articulation, and monitoring of both emotional and relational dimensions and the organizational and interpersonal dynamics of the care pathway ^43–45^. Patients with higher educational attainment often hold greater expectations regarding active participation in decision-making, clearer communication with clinicians, and closer attention to healthcare navigation and the long-term psychological implications of illness. Conversely, among participants with lower formal education, attention appears more focused on immediate, concrete aspects such as managing physical symptoms and perceiving overall health ^46^.

Participants reporting that household expenditure exceeded income more frequently mentioned financial concerns, indicating that perceived financial strain is associated with the salience of financial aspects of QoL. The focus on economic concerns among socioeconomically vulnerable participants aligns with global evidence identifying household income as an independent predictor of physical and mental QoL ^33,47^. For participants experiencing financial difficulties, economic concerns emerge as a particularly salient dimension of their QoL rather than a merely secondary stressor. From a policy perspective, recognizing this prominence is crucial, as financial toxicity, unlike many clinical side effects, is potentially modifiable through targeted social and welfare interventions.

Analysis by disability status shows that differences emerge specifically for physical symptoms, mobility and activity, and maintaining independence. Participants reporting a disability more frequently highlight physical symptoms, impaired mobility and activity, and concerns around preserving independence compared with those without disability, whereas other psychosocial, relational, and care-pathway domains remain broadly comparable across groups. These findings suggest that living with a disability heightens sensitivity to functional decline, symptom burden, and threats to everyday autonomy during cancer care ^48^.

Taken together, these findings offer valuable insights into what matters most to people living with and beyond cancer across Europe, demonstrating that while physical symptoms and overall health remain central across groups, patient priorities shift meaningfully according to age, sex, education, disability, and regional context. Recognizing these nuances is essential to delivering more tailored, person-centered care and support throughout the cancer continuum.

### Limitations, strengths and future directions

The present work has several limitations. A first limitation concerns the placement of the open-ended question at the end of the questionnaire, following the structured items and the WISP question. Responses may have been influenced by the topics addressed in the preceding questions (priming and question-order effects). Although, differently from the open-ended question, the WISP provided participants with an opportunity to report symptoms or problems not previously addressed in the questionnaire, it may also have influenced what they subsequently mentioned in the final open-ended question. A second limitation concerns the assessment of disability. The question “Do you identify yourself as a person with a disability?” does not distinguish between disability types or establish whether disability was pre-existing or related to cancer or its treatment, limiting the interpretation of the observed associations. However, its broad formulation allows participants to self-identify as having a disability regardless of its nature, origin or onset, acknowledging the potentially cumulative impact of different conditions on perceived QoL. Finally, given the descriptive and exploratory nature of the work, associations between participants’ sociodemographic and clinical characteristics and QoL subdomain mentions were examined using unadjusted analyses. Consequently, potential confounding cannot be excluded, and the observed differences should not be interpreted as independent associations.

Despite these limitations, the present work has several strengths. First, it benefits from a large and diverse sample of cancer patients and survivors across European regions, age groups, sexes, educational backgrounds, and disability statuses, allowing comparisons of freely reported QoL aspects across population groups. Second, the collaborative coding process, involving researchers working in pairs and resolving uncertainties through consensus, enabled most freely reported QoL aspects to be captured within the existing EUonQoL subdomains. This process also enriched the framework by identifying a new subdomain, environment, not explicitly captured by the structured questionnaire. Third, the active involvement of patients and caregivers as co-researchers throughout the research process strengthened the relevance and interpretation of the findings by incorporating lived-experience perspectives.

Future research should adopt strategies to improve the representativeness and accessibility of open-ended assessments, particularly among underrepresented populations. Further studies could investigate how question ordering and preceding questionnaire content influence what patients report in their own words, including the relationship between responses to the WISP and the open-ended question. Refinements to questionnaire design, such as incorporating explicit recall timeframes and more detailed disability measures, could improve the interpretation and comparability of findings. Future studies could also employ multivariable analyses to jointly assess the associations between QoL subdomains and the sociodemographic and clinical characteristics investigated in the present study.

The finalised EUonQoL-Kit will retain the open-ended question as a complementary component of standardised QoL assessment. However, manual coding of free-text responses required substantial resources, potentially limiting its scalability in large-scale or repeated data collections. Future work should explore automated or AI-assisted classification of responses into domains and subdomains, reducing resource requirements while preserving the value of patients’ own words. The manually coded dataset could serve as a reference standard for training and validating multilingual classification models, ensuring accuracy and consistency across languages and population groups, under human oversight.

## Conclusions

These findings highlight the multidimensional nature of QoL as perceived by people living with and beyond cancer, encompassing physical, psychological, social and healthcare-related aspects. Differences in reported QoL aspects across sociodemographic and clinical groups suggest that patients’ experiences and concerns vary across populations and contexts. Importantly, open-ended responses contributed to identifying a new environment subdomain, demonstrating the potential of patient-generated information to enrich existing QoL assessment frameworks. These findings support combining structured QoL measures with open-ended questions to capture broader patient perspectives and inform the development of more inclusive assessment tools and patient-centred cancer policies.

## Data Availability

The data are not currently publicly available. In accordance with the study protocol, they will be made available once fully anonymised, five years after completion of data collection.

## Acknowledgements

The authors would like to acknowledge the following members of the EUonQoL Working Group: Volker Arndt, Giovanni Apolone, Olga Balaoura, Christian Brandts, Anne Bredart, Tudor Ciuleanu, Claire Donohoe, Audrius Dulskas, Theres Fey, Laura Gangeri, Mahmut Gumus, Stein Kaasa, Sandra Lejniece, Maria Litwiniuk, Claudio Lombardo, Aline Machiavelli, Milana Mitric Askovic, Emma Nicklin, Helle Pappot, Madeline Pe, Morten Aagaard Petersen, Ivaylo Petrov, Ricardo Pietrobon, Vadim Pogonet, Vesna Ramljak, Alessandro Rizzo, Laurentiu Simion, Aude Sirven, Eda Tanrıkulu Simsek, Norbert Traiteur, Lonneke van de Poll, and Ines-Maria Vaz-Duarte-Luis.

In addition, the authors would like to thank all cancer patients and survivors who participated in the EUonQoL pilot study, as well as the healthcare professionals and research staff involved in data collection. They also gratefully acknowledge the patient representatives, clinical teams, participating centres, and EUonQoL consortium members who contributed to the development, implementation, and evaluation of the EUonQoL-Kit.

## Author contributions

S.I. and S.A. were responsible for the conceptualisation of the article and the writing of the original draft, incorporating input from the other authors. S.I. was responsible for the data analysis. M.E., I.M., C.D., C.H., T.K., and L.P. provided input on the choice of sociodemographic and clinical characteristics to explore, the interpretation of findings, and the most appropriate ways to visualise and communicate the results. C.B. made substantial contributions to the conception and design of the EUonQoL project, contributed to the conceptualisation of the article, and provided feedback on draft versions of the manuscript. All authors read and approved the final manuscript.

## Abbreviations

FDR: False Discovery Rate
HCP: Health Care Professional
PREMs: Patient-Reported Experience Measures
PROMs: Patient-Reported Outcome Measures
QoL: Quality of Life
WHO: World Health Organization
WISP: Write in Three Symptoms/Problems.

---

**Supplementary Figure S1. Quality of life aspects across EUonQoL subdomains by educational level.** Heatmap showing the frequency of mentions for each quality of life subdomain among participants with no formal or primary education (n = 366), lower secondary education (n = 704), upper secondary education (n = 1,481), and post-secondary education (n = 1,662). Values in each cell indicate the number (n) and percentage (%) of participants mentioning the corresponding subdomain, while colour intensity reflects the percentage of participants reporting that aspect. Subdomain labels with asterisks indicate a statistically significant association between the subdomain and educational level after False Discovery Rate correction (q < 0.01).

**Supplementary Figure S2. Quality of life aspects across EUonQoL subdomains by financial situation.** Heatmap showing the frequency of mentions for each quality of life subdomain among participants whose household spends less than its income (n = 1,675), about the same as its income (n = 1,777), or more than its income (n = 720). Values in each cell indicate the number (n) and percentage (%) of participants mentioning the corresponding subdomain, while colour intensity reflects the percentage of participants reporting that aspect. Subdomain labels with asterisks indicate a statistically significant association between the subdomain and financial situation after False Discovery Rate correction (q < 0.01).

**Supplementary Figure S3. Quality of life aspects across EUonQoL subdomains by disability status.** Heatmap showing the frequency of mentions for each quality of life subdomain among participants reporting no disability (n = 2,710), a disability (n = 1,174), or preferring not to disclose their disability status (n = 322). Values in each cell indicate the number (n) and percentage (%) of participants mentioning the corresponding subdomain, while colour intensity reflects the percentage of participants reporting that aspect. Subdomain labels with asterisks indicate a statistically significant association between the subdomain and disability status after False Discovery Rate correction (q < 0.01).

**Supplementary Figure S4. Quality of life aspects across EUonQoL subdomains by living arrangement.** Heatmap showing the frequency of mentions for each quality of life subdomain among participants living alone (n = 794) and those living with others (n = 3,430). Values in each cell indicate the number (n) and percentage (%) of participants mentioning the corresponding subdomain, while colour intensity reflects the % of participants reporting that aspect.

**Supplementary Figure S5. Quality of life aspects across EUonQoL subdomains by area of residence**. Heatmap showing the frequency of mentions for each quality of life subdomain among participants living in urban areas (n = 2,224), towns/suburbs (n = 1,281), and rural areas (n = 727). Values in each cell indicate the number (n) and percentage (%) of participants mentioning the corresponding subdomain, while colour intensity reflects the % of participants reporting that aspect.

