## Supplementary material for "“What do you feel most impacts your Quality of Life?”. A content analysis of responses to the EUonQoL-Kit open-ended question by sociodemographic and clinical characteristics of people living with and beyond cancer"

### Supplementary Table S1. Full final EUonQoL coding framework

| **Domain** | **Subdomain (= code)** | **Definition** |
| --- | --- | --- |
| Overarching all other domains | Environment | Meso- and macro-level factors, including politics, living conditions, economy on a societal level (including access to financial products/support/information), security, educational status (population-level) |
| Social health | Social roles and activities | Leisure activities/hobbies, leisure travel, social/daily activities, social life |
|  | Work | All answers related to 'work' |
|  | Relationships and connectivity | Relationship with partner/children/family/friends, impact on partner/children/family/friends, isolation from partner/children/family/friends, social connectivity, loneliness |
|  | Maintain independence | (In)dependence from others, ability to take care of yourself (physically, financially, etc.) |
|  | Financial aspects | Financial difficulties, individual or family-level financial situation, economic status |
| Psychological wellbeing | Emotions and feelings | Anxiety, worry, fear, depression, sadness, feeling stressed, feeling overwhelmed, shock of diagnosis, uncertainty, shame, symptom worries, future health worries, worrying about disease recurrence/progression, fear or anxiety about death or the dying process, grief |
|  | Future outlook | Future health outlook, future life plans/goals/opportunities |
|  | Spirituality | Spirituality, religiosity, feeling at peace, faith, hope |
|  | Meaning and purpose | A feeling of purpose in life, a sense of coherence, intention, fulfilment, satisfaction, direction, motivation |
|  | Concentration and memory | Maintaining concentration, memory |
|  | Positive impact | Any positive impact resulting from cancer experience, post-traumatic growth |
|  | Self-efficacy | Confidence in self to cope with disease, believing in yourself, confidence in one’s ability to influence events and control over one’s environment, attitude, positive thinking, personality, psyche, mental state, mental health, awareness, acceptance, lack of self-efficiency, lack of confidence |
| Physical health | Physical symptoms | Pain, tiredness, sleeping problems, appetite, nausea, constipation, diarrhoea, breathing problems, treatment side effects (in general), incontinence |
|  | Food and nutrition | All answers related to 'food' and 'nutrition' |
|  | Mobility and activity | Physical function, mobility, physical exercise, lifting and housework, being limited by energy imbalance, resting |
|  | Sex life | Sexual problems (physical), sexual interest, intimacy |
|  | Body image | (Dis)satisfaction with physical appearance |
| Overall health | Overall quality of life | Overall quality of life – a perception of life in the context of all individual, cultural, systemic, and other factors they relate to, overall/general wellbeing |
|  | Overall health | Health or lack thereof, overall health experience/satisfaction (both past and current), health perspective, physical health, disease, illness, age |
|  | Health behaviour | (Healthy) lifestyle, (positive) lifestyle changes |
| Healthcare experience | Communication with HCPs | Relationship with healthcare professionals (HCPs), attention of HCPs, clear communication/language, satisfaction with communication |
|  | Impact of care pathway | Impact of healthcare and medical appointments on work/daily activities/personal life, satisfaction with care received, access to good quality care (including treatment, medication, technology, equipment, competent staff, etc.), involvement in decisions related to treatment plan, shared decision-making |
| Methodological codes | Nothing / 0 | Answer *explicitly states* that nothing impacts quality of life most |
|  | Unrelated to cancer | Answer is *explicitly stated* to not be related to cancer |
|  | Incomprehensible | Answer is incomprehensible to the (co-)researchers that conduct the qualitative analysis |

### Supplementary Table S2. Participants' sociodemographic, clinical, and digital technology-related characteristics by target population

|  | **Overall**  N = 4,284 | **In active treatment**  N = 1,747 | **Survivors**  N = 1,255 | **In need of PC**  N = 1,282 |
| --- | --- | --- | --- | --- |
| **SOCIODEMOGRAPHIC** |  |  |  |  |
| **European region of data collection** |  |  |  |  |
| Northern | 863 (20.1%) | 345 (19.7%) | 249 (19.8%) | 269 (21.0%) |
| Eastern | 1,413 (33.0%) | 585 (33.5%) | 419 (33.4%) | 409 (31.9%) |
| Southern | 998 (23.3%) | 414 (23.7%) | 302 (24.1%) | 282 (22.0%) |
| Western | 1,010 (23.6%) | 403 (23.1%) | 285 (22.7%) | 322 (25.1%) |
| **Age (years)*** | 64.3 (53.6-72.3) | 63.3 (53.2-70.5) | 63.3 (51.0-72.4) | 65.7 (57.4-73.5) |
| Missing | 6 | 2 | 3 | 1 |
| **Sex** |  |  |  |  |
| Female | 2,238 (52.2%) | 871 (49.9%) | 681 (54.3%) | 686 (53.5%) |
| Male | 1,997 (46.6%) | 857 (49.1%) | 568 (45.3%) | 572 (44.6%) |
| Missing | 49 (1.1%) | 19 (1.1%) | 6 (0.5%) | 24 (1.9%) |
| **Education** |  |  |  |  |
| No formal or primary | 366 (8.5%) | 141 (8.1%) | 94 (7.5%) | 131 (10.2%) |
| Lower secondary | 704 (16.4%) | 310 (17.7%) | 180 (14.3%) | 214 (16.7%) |
| Upper secondary (e. g., High School) | 1,481 (34.6%) | 574 (32.9%) | 451 (35.9%) | 456 (35.6%) |
| Post secondary (e.g., College/University/Master/PhD) | 1,662 (38.8%) | 686 (39.3%) | 521 (41.5%) | 455 (35.5%) |
| Missing | 71 (1.7%) | 36 (2.1%) | 9 (0.7%) | 26 (2.0%) |
| **Employment status** |  |  |  |  |
| Employed | 1,540 (35.9%) | 667 (38.2%) | 565 (45.0%) | 308 (24.0%) |
| Unemployed (able and available to work) | 101 (2.4%) | 49 (2.8%) | 32 (2.5%) | 20 (1.6%) |
| Unable to work due to permanent health problems | 418 (9.8%) | 173 (9.9%) | 47 (3.7%) | 198 (15.4%) |
| Retired | 1,923 (44.9%) | 714 (40.9%) | 546 (43.5%) | 663 (51.7%) |
| Other | 187 (4.4%) | 94 (5.4%) | 45 (3.6%) | 48 (3.7%) |
| Missing | 115 (2.7%) | 50 (2.9%) | 20 (1.6%) | 45 (3.5%) |
| **Financial situation** |  |  |  |  |
| Spends less than income | 1,675 (39.1%) | 737 (42.2%) | 521 (41.5%) | 417 (32.5%) |
| Spends about the same as income | 1,777 (41.5%) | 688 (39.4%) | 537 (42.8%) | 552 (43.1%) |
| Spends more than income | 720 (16.8%) | 276 (15.8%) | 178 (14.2%) | 266 (20.7%) |
| Missing | 112 (2.6%) | 46 (2.6%) | 19 (1.5%) | 47 (3.7%) |
| **Living arrangement** |  |  |  |  |
| Lives alone | 794 (18.5%) | 284 (16.3%) | 230 (18.3%) | 280 (21.8%) |
| Lives with others (spouse/partner, child(ren), other adults, in an institution) | 3,430 (80.1%) | 1,437 (82.3%) | 1,015 (80.9%) | 978 (76.3%) |
| Missing | 60 (1.4%) | 26 (1.5%) | 10 (0.8%) | 24 (1.9%) |
| **Area of residence** |  |  |  |  |
| Urban | 2,224 (51.9%) | 894 (51.2%) | 660 (52.6%) | 670 (52.3%) |
| Town/suburb | 1,281 (29.9%) | 510 (29.2%) | 400 (31.9%) | 371 (28.9%) |
| Rural | 727 (17.0%) | 324 (18.5%) | 188 (15.0%) | 215 (16.8%) |
| Missing | 52 (1.2%) | 19 (1.1%) | 7 (0.6%) | 26 (2.0%) |
| **CLINICAL** |  |  |  |  |
| **Primary cancer diagnosis*** |  |  |  |  |
| Breast | 869 (20.3%) | 341 (19.5%) | 276 (22.0%) | 252 (19.7%) |
| Digestive | 935 (21.8%) | 382 (21.9%) | 234 (18.6%) | 319 (24.9%) |
| Genito-urinary | 972 (22.7%) | 412 (23.6%) | 300 (23.9%) | 260 (20.3%) |
| Haematological | 451 (10.5%) | 215 (12.3%) | 154 (12.3%) | 82 (6.4%) |
| Thoracic | 546 (12.7%) | 231 (13.2%) | 127 (10.1%) | 188 (14.7%) |
| Other | 504 (11.8%) | 164 (9.4%) | 160 (12.7%) | 180 (14.0%) |
| Missing | 7 (0.2%) | 2 (0.1%) | 4 (0.3%) | 1 (0.1%) |
| **ECOG performance status*** |  |  |  |  |
| 0 | 1,877 (43.8%) | 891 (51.0%) | 798 (63.6%) | 188 (14.7%) |
| 1 | 1,315 (30.7%) | 651 (37.3%) | 307 (24.5%) | 357 (27.8%) |
| 2 | 579 (13.5%) | 122 (7.0%) | 50 (4.0%) | 407 (31.7%) |
| 3 | 274 (6.4%) | 20 (1.1%) | 8 (0.6%) | 246 (19.2%) |
| 4 | 54 (1.3%) | 4 (0.2%) | 2 (0.2%) | 48 (3.7%) |
| Missing | 185 (4.3%) | 59 (3.4%) | 90 (7.2%) | 36 (2.8%) |
| **Disability** |  |  |  |  |
| No | 2,710 (63.3%) | 1,166 (66.7%) | 899 (71.6%) | 645 (50.3%) |
| Yes | 1,174 (27.4%) | 399 (22.8%) | 286 (22.8%) | 489 (38.1%) |
| Prefer not to say | 322 (7.5%) | 147 (8.4%) | 64 (5.1%) | 111 (8.7%) |
| Missing | 78 (1.8%) | 35 (2.0%) | 6 (0.5%) | 37 (2.9%) |
| **DIGITAL TECHNOLOGY USE** |  |  |  |  |
| **Digital device use in the last 3 months** |  |  |  |  |
| Less than once a week | 280 (6.5%) | 99 (5.7%) | 62 (4.9%) | 119 (9.3%) |
| At least once a week (but not every day) | 316 (7.4%) | 125 (7.2%) | 68 (5.4%) | 123 (9.6%) |
| Every day or almost every day | 909 (21.2%) | 360 (20.6%) | 255 (20.3%) | 294 (22.9%) |
| Several times during the day | 2,758 (64.4%) | 1,158 (66.3%) | 867 (69.1%) | 733 (57.2%) |
| Missing | 21 (0.5%) | 5 (0.3%) | 3 (0.2%) | 13 (1.0%) |
| **Internet use in the last 3 months** |  |  |  |  |
| Less than once a week | 352 (8.2%) | 129 (7.4%) | 80 (6.4%) | 143 (11.2%) |
| At least once a week (but not every day) | 355 (8.3%) | 142 (8.1%) | 85 (6.8%) | 128 (10.0%) |
| Every day or almost every day | 897 (20.9%) | 341 (19.5%) | 255 (20.3%) | 301 (23.5%) |
| Several times during the day | 2,654 (62.0%) | 1,127 (64.5%) | 831 (66.2%) | 696 (54.3%) |
| Missing | 26 (0.6%) | 8 (0.5%) | 4 (0.3%) | 14 (1.1%) |

*Data are presented as* n *(%) for categorical variables and median (Q1-Q3) for age.* Target population, age, primary cancer diagnosis, and ECOG performance status were reported by healthcare professionals (*); all other variables were self-reported by participants.

### Supplementary Figure S1. Quality of life aspects across EUonQoL subdomains by educational level

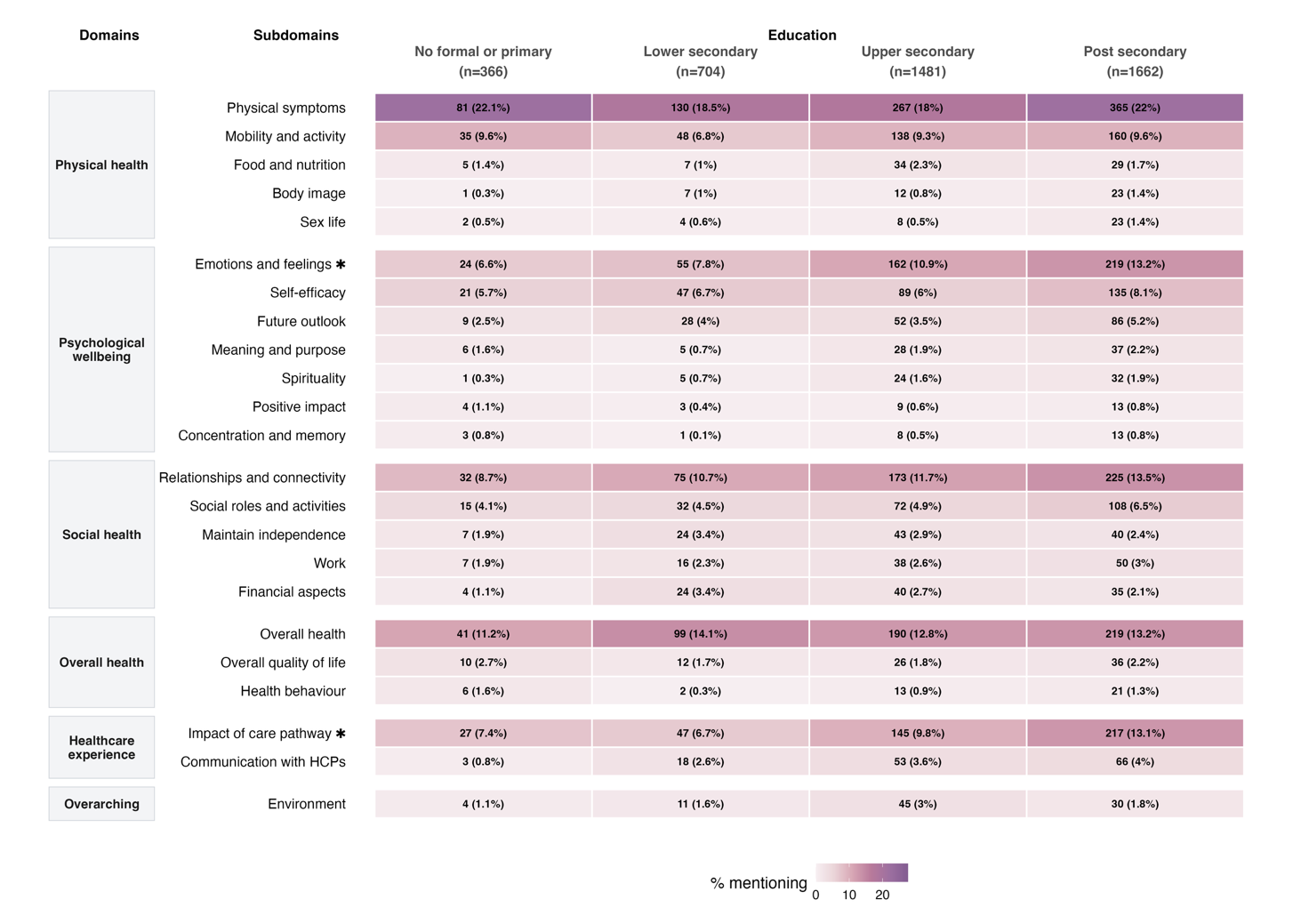

### Supplementary Figure S2. Quality of life aspects across EUonQoL subdomains by financial situation

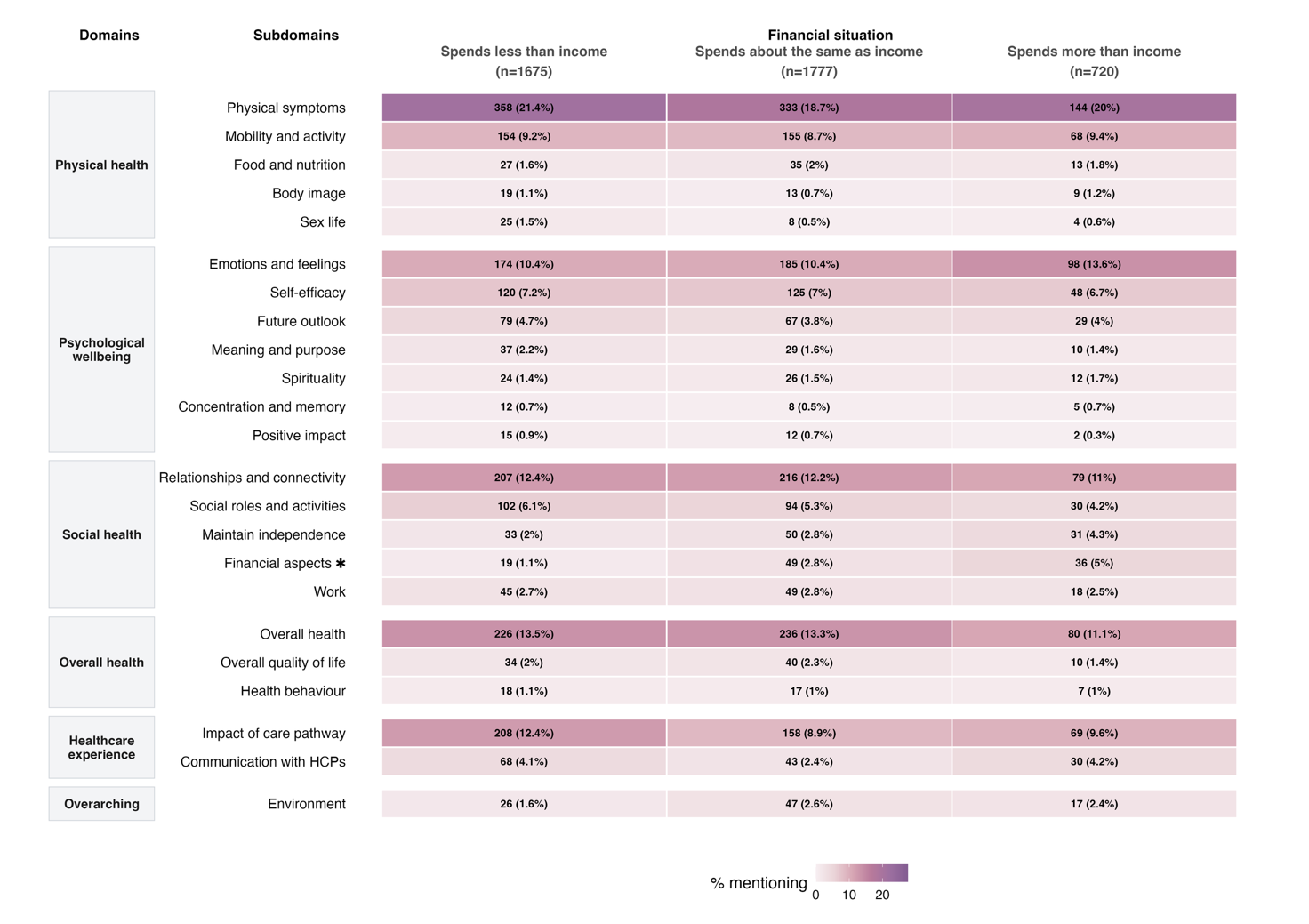

### Supplementary Figure S3. Quality of life aspects across EUonQoL subdomains by disability status

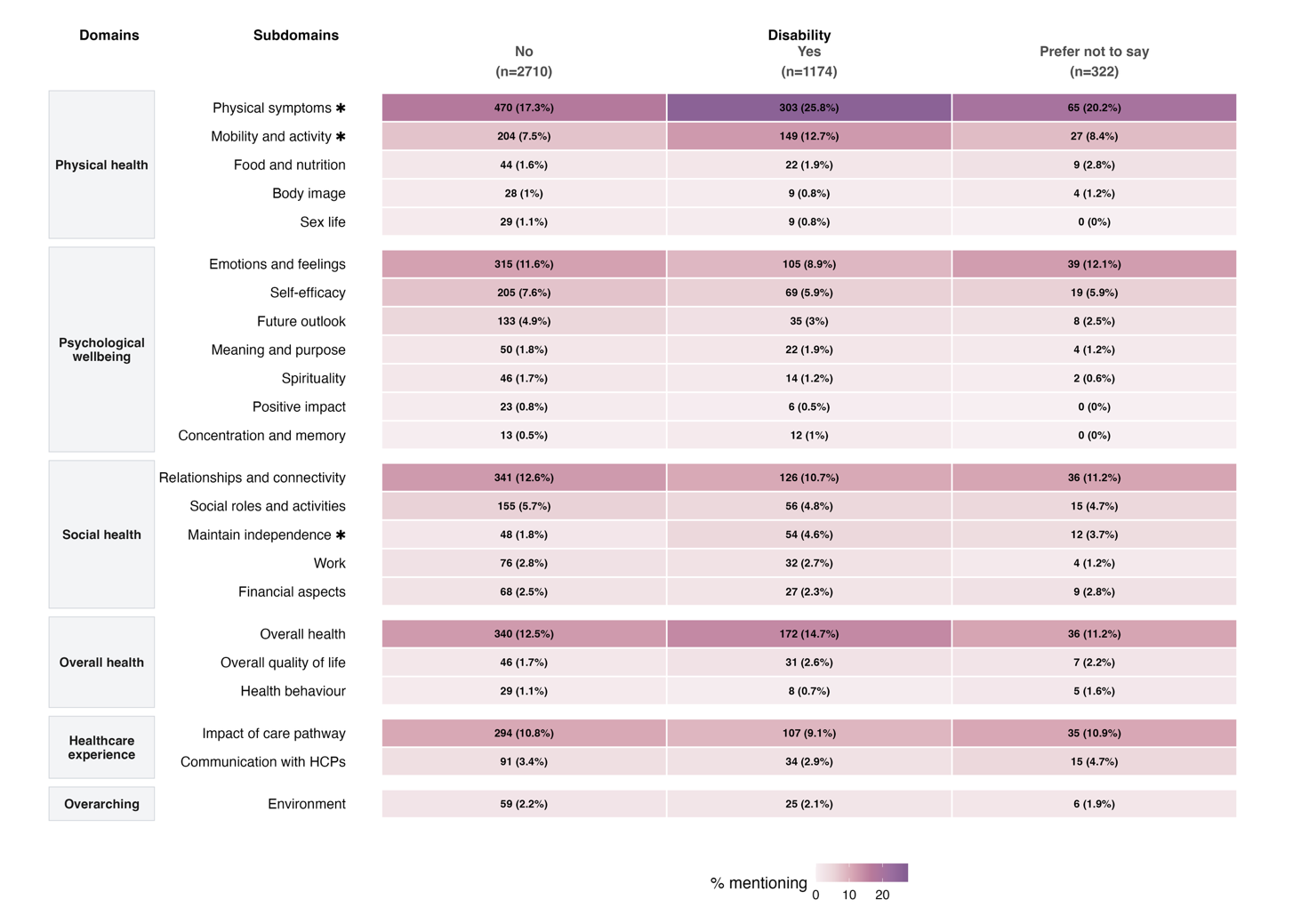

### Supplementary Figure S4. Quality of life aspects across EUonQoL subdomains by living arrangement

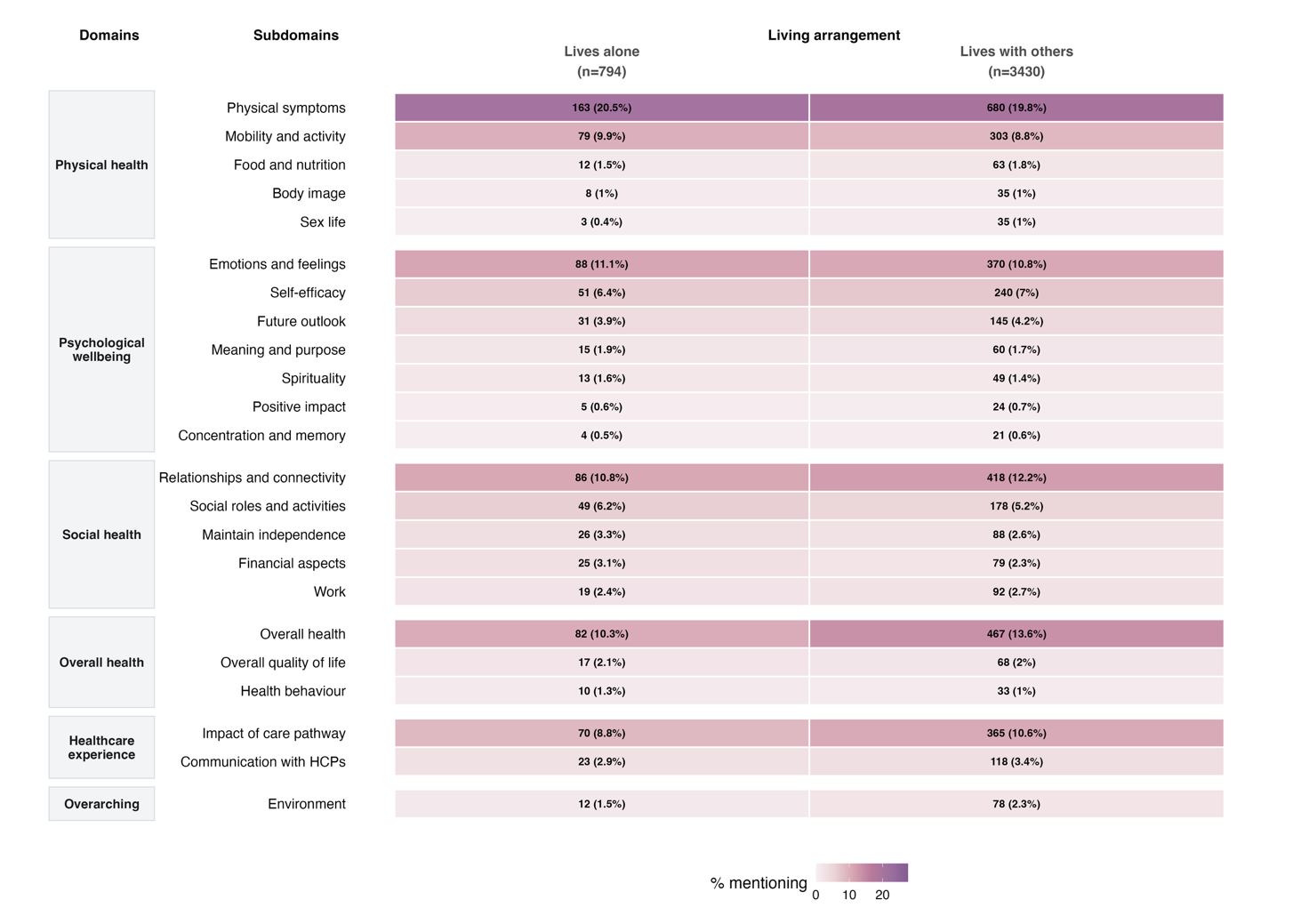

### Supplementary Figure S5. Quality of life aspects across EUonQoL subdomains by area of residence

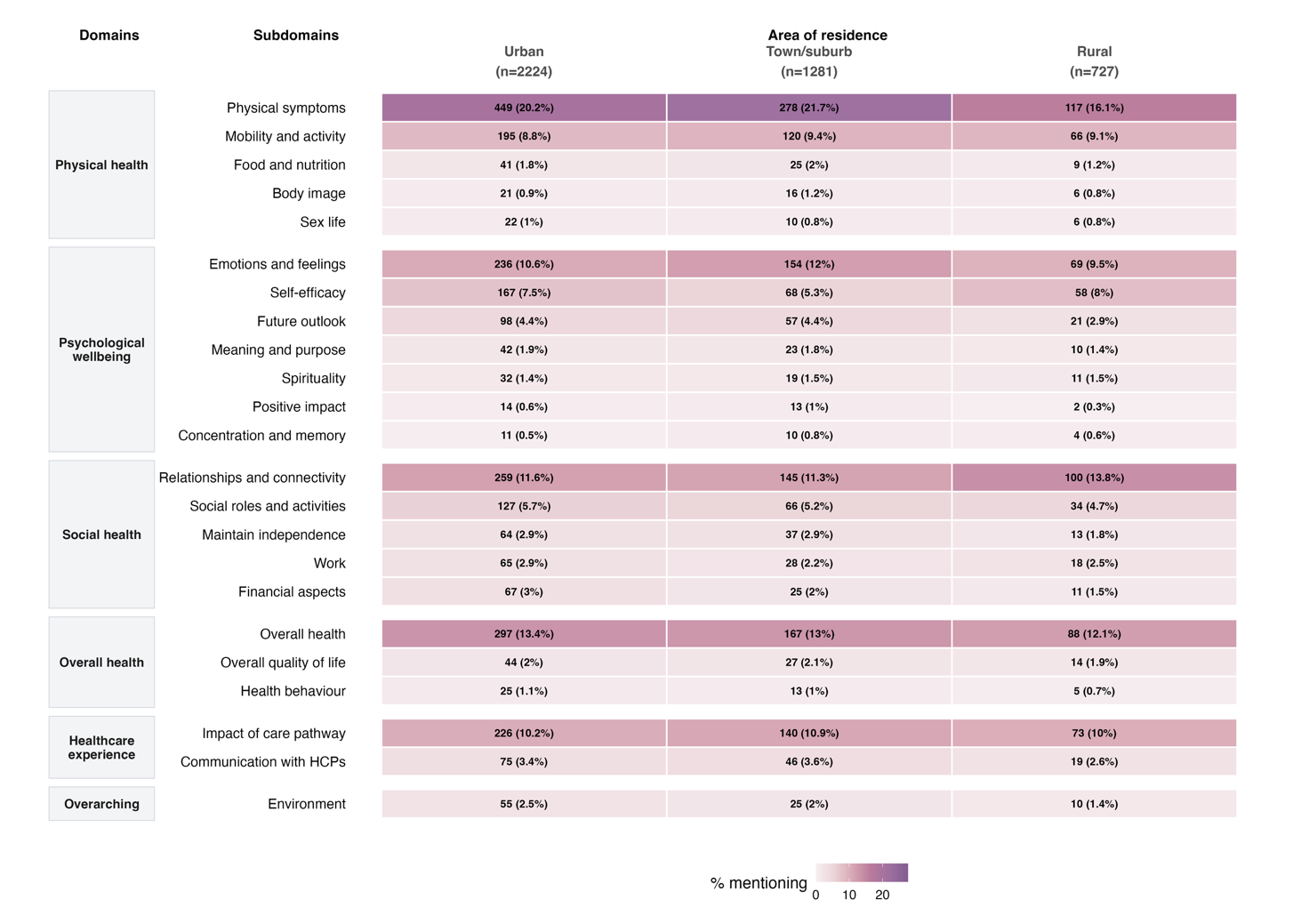
